# Cost-effectiveness of training nephrologists for four East African countries

**DOI:** 10.64898/2026.12.21.26371167

**Authors:** Marcello Tonelli, Scott Klarenbach

## Abstract

**Introduction:** The shortage of nephrologists in sub-Saharan Africa is well-described, but the health benefit of training additional nephrologists has not been quantified. We estimated the cost-effectiveness of funding nephrology fellowships for physicians from four East African countries, using criteria from GiveWell (a major philanthropic funder) as a benchmark.

**Methods:** We did a decision-analysis modeling study of one two-year fellowship (US$65,694) for a physician from Kenya, Uganda, Ethiopia or Tanzania, taking the perspective of a philanthropic funder. We modeled sustained treatment of diabetic kidney disease and dialysis for adults with acute kidney injury over a 25-year career, allowing for fellows who do not complete training or return home. Benefits were discounted at 4% per year and expressed as multiples of GiveWell’s benchmark (funding threshold: six) and as disability-adjusted life-years (DALYs) averted. Kidney failure was assumed to be untreated (Scenario A) or treated with dialysis (Scenario B).

**Results:** Each fellowship postponed or prevented 142 deaths in Scenario A and 95 in Scenario B after discounting (US$461 and US$694 per death). The benefit was 41 and 30 times the benchmark, respectively, and remained above the funding threshold in all one-way sensitivity analyses (range 20 to 68) and when three influential inputs were simultaneously set to their least favorable values (12 and 10). For the funder, the cost per DALY averted was US$37 and US$47; for the health system, it was US$722 in Scenario A, whereas funding the fellowship was cost-saving in Scenario B.

**Conclusion:** Funding fellowships to train nephrologists for East Africa is likely to yield large health benefits at low costs, and offers good value for society and for philanthropic funders.

## BACKGROUND

Kidney disease is a major public health challenge and includes acute kidney injury (AKI) as well as chronic kidney disease (CKD). Both forms of kidney disease are common, associated with substantial morbidity and mortality [1], and potentially amenable to treatment. Use of medications that control blood pressure, block the renin-angiotensin-aldosterone system and inhibit sodium-glucose cotransporter-2 can slow the loss of kidney function and reduce the risk of cardiovascular events and death among people with CKD [2–5], whereas timely dialysis is often lifesaving for people with severe AKI [6]. Delivery of these treatments depends on the availability of nephrologists, who provide care directly, lead multidisciplinary teams, and train future nephrologists as well as other health workers. Accordingly, the 2025 World Health Assembly resolution on kidney health calls on all member states to strengthen the workforce for kidney care [7].

The burden of kidney disease is high and growing in sub-Saharan Africa [1,8], whereas the number of practicing nephrologists is extremely low: the median density in Africa is 1.1 nephrologists per million population, and ranges from 0.2 to 0.9 per million population in Ethiopia, Uganda, Tanzania and Kenya [9]. This shortage is a key challenge for the prevention and control of kidney disease in the region [10]. However, although the need for a larger workforce is widely acknowledged, to our knowledge the health benefit that would result from training additional nephrologists has not been quantified.

The International Society of Nephrology (ISN) has funded fellowships for physicians from low- and middle-income countries since 1985, and the large majority of recent fellows have returned to practice in their home countries [10,11]; the program could train more nephrologists if additional funding were available. Since funders must choose between competing priorities, an estimate of the health benefit that results from each fellowship would help to inform their decisions.

We did this study to estimate the health benefit and cost-effectiveness of funding nephrology fellowships for physicians from four countries in East Africa.

## METHODS

### Design and perspective

We did a decision-analysis modeling study to estimate the health benefit that results from funding one two-year nephrology fellowship for a physician from Kenya, Uganda, Ethiopia or Tanzania. We expressed that benefit in the units of value used by GiveWell (a major philanthropic funder), on which preventing the death of a 40-year-old is assigned 86 units and avoiding one year of disability 2.3 units, so that it could be compared with the threshold that GiveWell applies when evaluating grant applications [12–14]. The analysis took the perspective of a philanthropic funder: the cost comprised the cost of the fellowship, whereas costs borne by governments, insurers and families (medicines, laboratory testing, dialysis and the salaries of former fellows) were excluded. This study did not involve human participants or individual patient data, so approval by a research ethics board was not required. Additional details are provided in the Methods Appendix.

### Structure of the model

Because of the severe workforce shortage in the target countries, we assumed that each trained nephrologist would treat patients who would otherwise go untreated. We modeled the clinical output of one nephrologist in one year of practice and multiplied it by the number of years of practice (Figure 1), considering the two activities for which the evidence of benefit is strongest: sustained medical treatment of people with CKD, and dialysis for adults with severe AKI.

**Figure 1.**
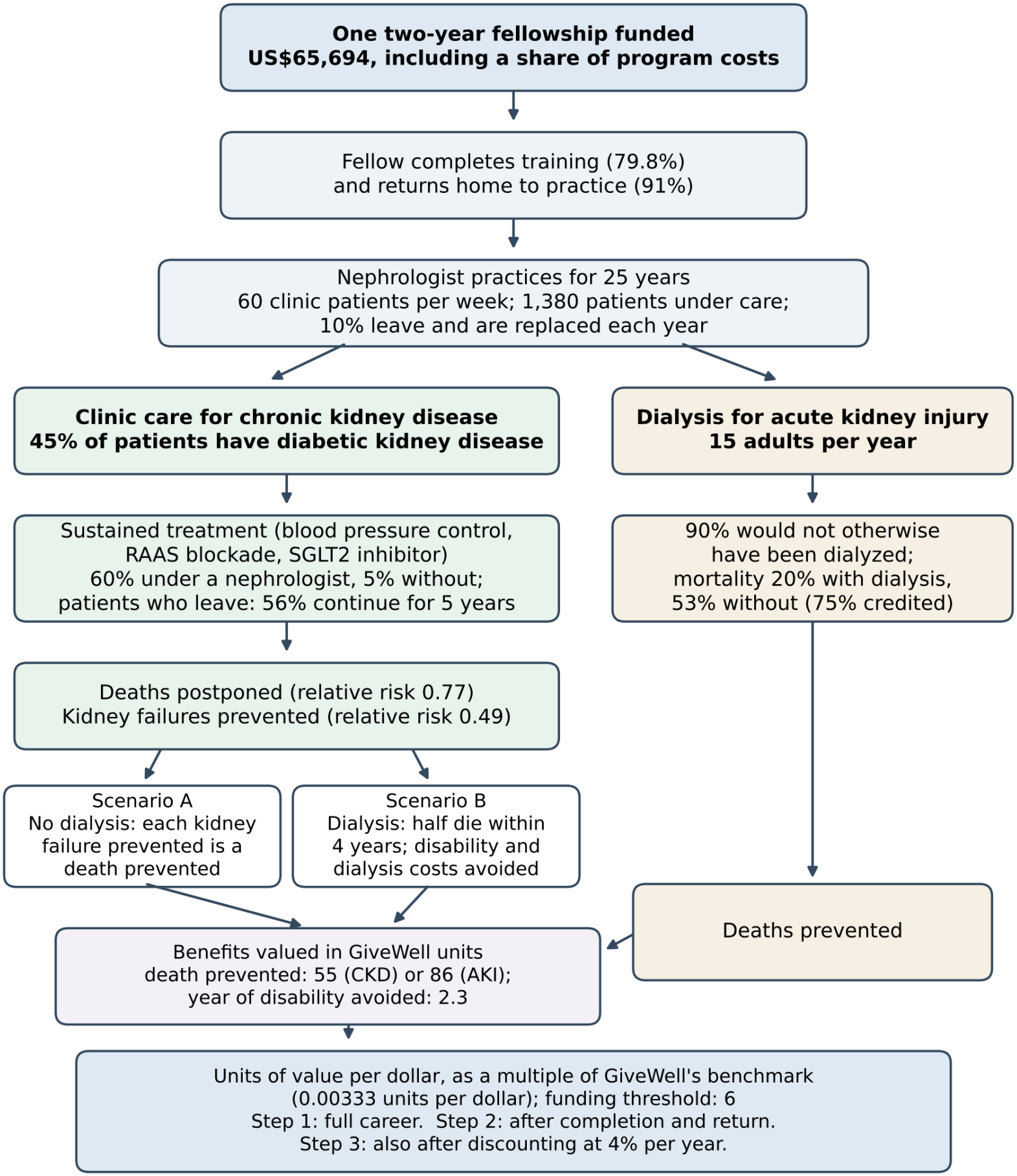
Structure of the model. RAAS, renin-angiotensin-aldosterone system; SGLT2, sodium-glucose cotransporter-2; CKD, chronic kidney disease; AKI, acute kidney injury. Completion of training and return home (second box) are applied from Step 2 onward.

### Patients under care

Based on reports from colleagues in Ghana, Kenya, Tanzania, Uganda and Nigeria, we assumed that each nephrologist would see 60 clinic patients per week. In addition to their outpatient duties, these nephrologists typically provide dialysis and inpatient care. With 46 clinic weeks per year and an average of two visits per patient per year, each nephrologist would have 1,380 patients under care at any time. We assumed that 10% of patients would leave care each year because of death, kidney failure, outmigration or loss to follow-up, and would be replaced by an equal number of new patients.

### Sustained treatment of diabetic kidney disease

In the primary analysis, we assessed benefit only for patients with diabetic kidney disease, who were assumed to account for 45% of the nephrologist’s patients [15–17]. Appropriate treatment was defined as the combination of blood pressure control, blockade of the renin-angiotensin-aldosterone system (RAAS) and a sodium-glucose cotransporter-2 (SGLT2) inhibitor. We assumed that 60% of these patients would receive sustained appropriate treatment under the care of a nephrologist, as compared to 5% in the absence of nephrologist care.

In the absence of treatment, we assumed annual risks of 4.0% for death from any cause [16], 3.95% for kidney failure [15,18] and 4.2% for myocardial infarction, stroke or cardiovascular death [19]. Treatment effects were taken from randomized trials and meta-analyses of trials (Table 1): the combined relative risk was 0.77 for death from any cause [2,3,5] and 0.49 for kidney failure [3,4]. We counted cardiovascular events prevented (combined relative risk 0.73 [4,20]) but did not assign them any value, to avoid double-counting of cardiovascular deaths.

**Table 1.** Key inputs for the model.

| **Input** | **Value** | **Source** |
|---|---|---|
| **Patients under care** |  |  |
| Clinic visits per nephrologist per week | 60 | Personal communications with colleagues practicing in Ghana, Kenya, Tanzania, Uganda and Nigeria, December 2026 |
| Clinic weeks per year | 46 | Assumption |
| Clinic visits per patient per year | 2 (sensitivity analysis: 4) | Assumption |
| Share of patients who leave care each year and are replaced | 10% | Assumption |
| Share of patients with diabetic kidney disease | 45% | Clinic series [15-17] |
| **Sustained treatment** |  |  |
| Share on treatment without a nephrologist | 5% | Assumption |
| Share on treatment under a nephrologist | 60% (sensitivity analyses: 80%, 40%) | Assumption |
| **Annual risks without treatment** |  |  |
| Death from any cause | 4.0% | Dodoma cohort [16] |
| Kidney failure | 3.95% | Derived [15,18] |
| Myocardial infarction, stroke or cardiovascular death | 4.2% | Derived from [19] |
| **Treatment effects (relative risk)** |  |  |
| Blood pressure control: death | 0.86 | Meta-analysis of 18 trials [2] |
| RAAS blockade: death | 1.00 | RENAAL [3] |
| SGLT2 inhibitor: death | 0.90 | Midpoint of cardiovascular (0.86) and non-cardiovascular (0.94) death [5] |
| RAAS blockade: kidney failure | 0.72 | RENAAL [3] |
| SGLT2 inhibitor added to RAAS blockade: kidney failure | 0.68 | CREDENCE [4] |
| SGLT2 inhibitor: cardiovascular events | 0.80 | CREDENCE [4] |
| Blood pressure control: cardiovascular events | 0.91 | Meta-analysis [20] |
| **Patients who leave the clinic** |  |  |
| Share who continue treatment | 56% | Meta-analysis of adherence [25] |
| Years of continued treatment counted | 5 | Assumption |
| Annual risks relative to patients under care | 0.5 | Assumption, informed by [26] |
| **Kidney failure treated with dialysis (Scenario B)** |  |  |
| Share who die within four years | 50% | Assumption |
| Years after kidney failure over which dialysis is counted | 10 (expected time on dialysis: 4.75) | Assumption |
| Cost of dialysis per patient per year | US\$8,000 | [21-23] |
| Disability weights: dialysis; stage 4 CKD | 0.571; 0.104 | Global Burden of Disease [24] |
| **Acute kidney injury** |  |  |
| Adults dialyzed per nephrologist per year | 15 | Unit series [28-30] |
| Share who would not otherwise have been dialyzed | 90% | Assumption |
| Mortality without and with dialysis | 53%; 20% | Dar es Salaam series [31] |
| Share of the mortality difference credited to dialysis | 75% | Assumption |
| **Valuation and cost** |  |  |
| Value of a death prevented: CKD; AKI | 55; 86 units | GiveWell [13] |
| Value of a year lost to disability avoided | 2.3 units | GiveWell [13] |
| Benchmark; funding threshold | 0.00333 units per US\$; 6 times | GiveWell [12,14,49] |
| Cost per fellow funded, with share of program costs | US\$65,694 | Program budget |
| **Career and reductions** |  |  |
| Years of practice | 25 | Assumption |
| Completion of training; return home | 79.8%; 91% | ISN, unpublished data; [11] |
| Discount rate; years from grant to practice | 4% per year; 3.5 | Assumption |
| **Health system costs (Table 5)** |  |  |
| Medicines and monitoring per patient per year | US\$180 (range US\$36 to US\$479) | [37-42] |
| Salary of a nephrologist per year | US\$26,000 (range US\$2,900 to US\$53,500) | [43-45] |
| Dialysis for AKI per course | US\$1,900 (range US\$1,040 to US\$3,550) | [35] |
| Dialysis for kidney failure per patient per year | US\$8,000 (range US\$2,900 to US\$27,400) | [21-23,43] |
| Years of life gained per death averted: CKD; AKI | 15; 30 (life tables: 21; 34; shorter: 10; 20) | Assumption; [46] |

CKD, chronic kidney disease; AKI, acute kidney injury; RAAS, renin-angiotensin-aldosterone system; SGLT2, sodium-glucose cotransporter-2; ISN, International Society of Nephrology.

### Kidney failure

Since access to dialysis for kidney failure varies between and within the four countries, we modeled two scenarios that represent the extremes of the range, assuming that the truth lies between the two. In Scenario A, no patient with kidney failure receives dialysis, so that every kidney failure prevented is a death prevented and no cost is incurred. In Scenario B, every patient with kidney failure receives dialysis; half die within four years (as compared to 12% of treated patients without kidney failure) and dialysis costs US$8,000 per patient per year [21–23]. We valued time on dialysis (an expected 4.75 years per patient) using the difference between the disability weights for kidney failure treated with dialysis and stage 4 CKD [24]. We reported the averted costs of dialysis in dollars and excluded them from the main estimates.

### Patients who are lost to follow-up

Because a patient who has been started on effective treatment continues to benefit whether or not they return to the clinic, we assumed that 56% of patients who left care for reasons other than death or kidney failure (3.8% of patients per year) would continue treatment [25] for five years, with annual risks that were half those of patients who remained under care [26]. We did not ascribe any benefit after five years.

### Patients without diabetic kidney disease

Although the relative effects of SGLT2 inhibitors are similar in people with and without diabetes [5,27], in the main analysis we assumed that the 55% of patients without diabetes would receive no benefit. In a sensitivity analysis, we assumed that these patients would derive half the benefit of patients with diabetic kidney disease.

### Acute kidney injury

We assumed that each nephrologist would provide acute dialysis for 15 adults with AKI per year, of whom 90% would not otherwise have received dialysis [28–30]. Mortality was taken as 53% when dialysis was needed and not received and 20% when it was received [31]. Because these data were from a cohort that was not randomized and that included patients with both acute and chronic kidney failure, we assumed that only 75% of the apparent benefit was due to dialysis, which is compatible with prior literature [6,32]. We did not include any benefit from the treatment of children with AKI or of adults with AKI who did not require dialysis. We did not include the costs or consequences of chronic dialysis for patients whose kidney function did not recover.

### Valuation, cost and reductions applied

We used GiveWell’s approach to valuation of clinical benefits. Deaths prevented were valued at 55 units for patients with CKD (median age 55y [16]) and 86 units for patients with AKI (median age 40y), and each year lived with disability that was averted at 2.3 units [13]. The cost per fellow funded was US$65,694, which comprised the fellowship (US$52,800) and a proportionate share of program costs. We expressed cost-effectiveness as a multiple of GiveWell’s benchmark of 0.00333 units of value per dollar [49], which GiveWell’s public summary rounds to approximately 0.003 [12]; GiveWell’s funding threshold at present is six times this benchmark [12,14].

We report results in three steps. Step 1 assumed that the fellow completes training, returns home and practices for 25 years. Step 2 also allowed for fellows who do not complete training (79.8% completion) or do not return home to practice (91% return) [11]. Step 3 also discounted future benefits at 4% per year; in Scenario B, years on dialysis and deaths on dialysis were also discounted over the years after kidney failure in which they would have occurred.

### Sensitivity analyses and benefits not included

In sensitivity analyses, we varied the proportion of patients on sustained treatment under a nephrologist (80% and 40%), the number of visits per patient per year (four), and the number of clinic patients per nephrologist per week (22 and 120). Because nurses or primary care clinicians could deliver part of this treatment, we also increased the proportion of patients on treatment without a nephrologist from 5% to 30% and to 60% (at which chronic care by a nephrologist adds no benefit). In a further analysis, all newly treated patients were assumed to be already receiving blood pressure control and RAAS blockade, so that only the SGLT2 inhibitor was added. We also reduced the effects of chronic care and of dialysis for AKI together, to identify the combinations at which the multiple fell below the funding threshold (Supplementary Figure 1). We also varied 22 inputs one at a time across ranges taken from published confidence intervals or alternative published estimates where available, and from stated assumptions otherwise (Figure 2). Finally, we set three influential inputs to their least favorable values simultaneously (22 clinic patients per week, 40% of patients on treatment, and the lower published estimate of the benefit of dialysis for AKI). In a probabilistic sensitivity analysis, we varied 25 inputs simultaneously over 10,000 iterations, drawing each from a distribution based on its published confidence interval or its range (Methods Appendix); the discount rate, the values assigned to deaths and the structural assumptions were held fixed.

**Figure 2.**
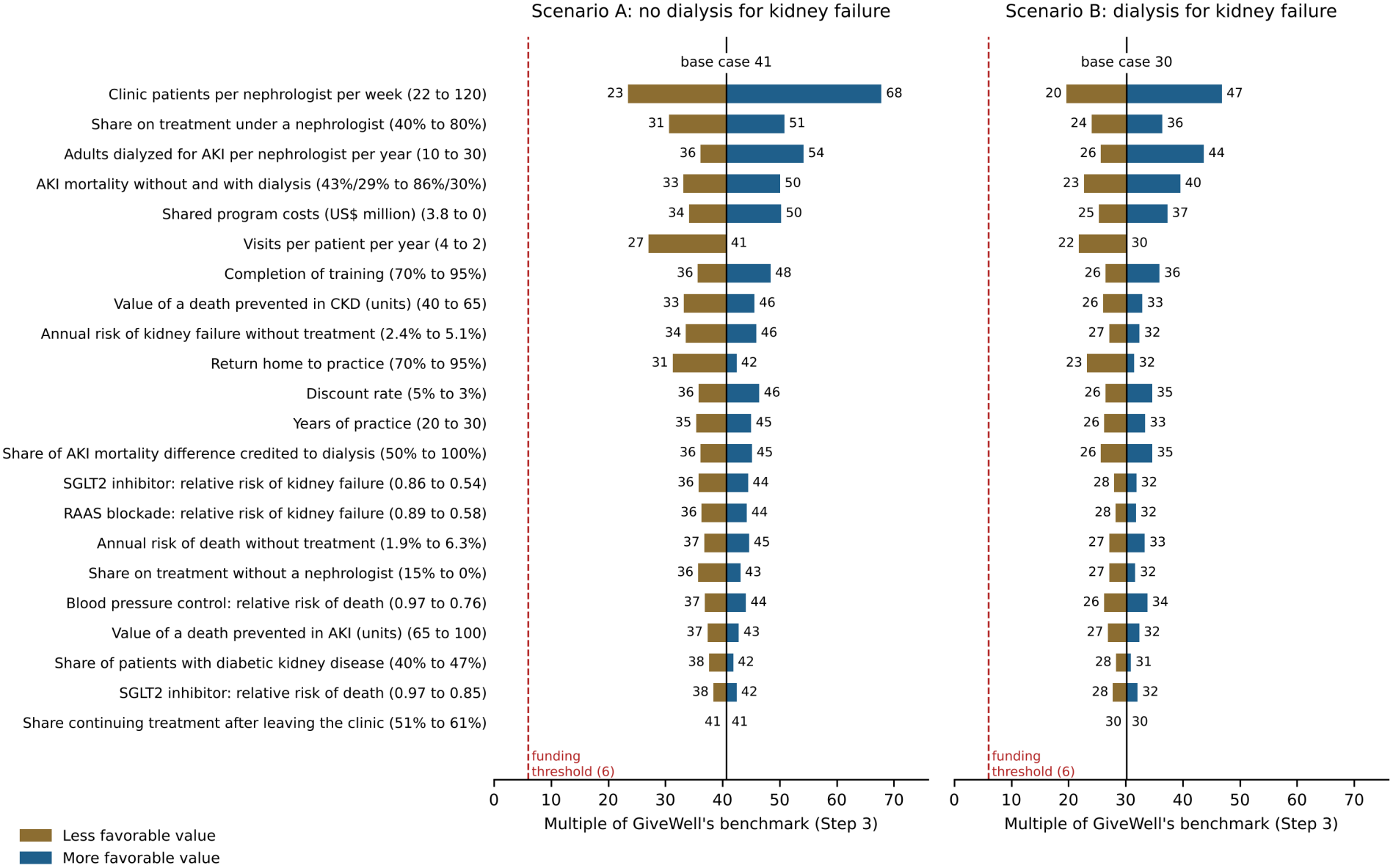
One-way sensitivity analyses: multiple of GiveWell’s benchmark at Step 3 for diabetic kidney disease and AKI together. Each bar shows the result when one input is set to the less favorable or the more favorable end of its range and all other inputs are held at their base-case values. The solid vertical line shows the base case and the dashed line shows the funding threshold. Ranges were the 95% confidence intervals for treatment effects [2–5]; alternative published estimates for the annual risks of death [26] and kidney failure [15,17,18], for adherence to treatment [25] and for mortality in AKI [6,32]; the midpoint of the range reported by a colleague in Nigeria and the highest report from colleagues for the number of clinic patients per week; GiveWell’s values at adjacent age bands for deaths prevented [13]; and assumptions for the remaining inputs.

Since the main analysis omits several benefits that are plausible but difficult to quantify, we estimated the potential size of each using illustrative values: longer or more complete continuation of treatment after patients leave the clinic; a larger number of adults with AKI; treatment of inpatients with other kidney-related problems; and additional patients managed by supervised health professionals or by nephrologists trained by the returned fellow. We also examined four inputs that could reasonably take more favorable values (completion of training, the value assigned to a death in CKD, the length of career, and the benefit assigned to patients without diabetic kidney disease). These illustrative analyses were excluded from the main results.

### Results in conventional units

To allow comparison with other economic evaluations, we also expressed results in conventional units: deaths averted, life-years gained and disability-adjusted life-years (DALYs) averted. We assumed that each death averted led to 15 additional years of life in a patient with CKD and 30 in an adult with AKI, discounted at 4% per year; in sensitivity analyses, we used the life expectancy at the corresponding ages in the four countries (approximately 21 and 34 years [46]) and shorter values of 10 and 20 years. The value for CKD is consistent with the annual risks used in the model, which imply a remaining life expectancy in Scenario A of approximately 12 years without treatment and 20 years with sustained treatment. We also repeated the analysis with a discount rate of 3% per year [51].

We considered two perspectives. The perspective of the funder included only the cost of the fellowship. The perspective of the health system also included the cost of medicines and monitoring for the additional patients who receive sustained treatment (US$180 per patient per year [37–42]; Supplementary Table 1), the salary of the nephrologist (US$26,000 per year [43–45]; Supplementary Table 2), the cost of dialysis for AKI (US$1,900 per course [35]) and, in Scenario B, the reduction in spending on dialysis resulting from averted kidney failure. All costs are incremental to those incurred without the additional nephrologist that results from funding the training program. We varied each unit cost across the range of published values (Table 5).

We compared results with published opportunity-cost thresholds for the four countries (US$117 to US$647 per DALY averted in 2015 US dollars [47]; approximately US$155 to US$856 in 2024 dollars [50]) and with gross domestic product per person (US$1,078 to US$2,133 in 2024 [48]).

### Reporting

We reported this study according to the Consolidated Health Economic Evaluation Reporting Standards (CHEERS) 2022 statement [52]. We did not prepare a health economic analysis plan before doing the analysis. Patients and the public were not involved in the design, conduct or reporting of the study. Unit costs are in US dollars as reported by each source, or converted at the exchange rates shown in Supplementary Tables 1 and 2, and were not adjusted to a common price year. The model was built in Microsoft Excel and is available from the corresponding author on request.

**Table 2.** Results for one fellowship funded.

| **Outcome** | **Step 1: full 25-year career** | **Step 2: after non-completion and non-return** | **Step 3: Step 2, with benefits discounted** |
|---|---|---|---|
| Years of practice counted | 25 | 18.2 | 10.3 |
| **Both scenarios** |  |  |  |
| Patients under care at any time | 1,380 | 1,380 | 1,380 |
| People treated over the career | 4,692 | 3,407 | 3,407 |
| Patient-years of added treatment, diabetic kidney disease | 9,448 | 6,861 | 3,887 |
| Deaths postponed by treatment (direct effect) | 81 | 59 | 33 |
| Kidney failures prevented | 181 | 132 | 75 |
| Cardiovascular events prevented (non-fatal events not valued) | 103 | 75 | 42 |
| Deaths prevented in AKI | 84 | 61 | 34 |
| Multiple of benchmark: AKI alone | 33× | 24× | 14× |
| Multiple of benchmark: chronic care, deaths postponed only | 20× | 15× | 8× |
| **Scenario A: no dialysis for kidney failure** |  |  |  |
| Deaths prevented by preventing kidney failure | 181 | 132 | 75 |
| Multiple of benchmark: diabetic kidney disease and AKI | 99× | 72× | 41× |
| Subtotal: patients without diabetic kidney disease, at half the benefit | 40× | 29× | 17× |
| Total including patients without diabetic kidney disease | 139× | 101× | 57× |
| Cost per death postponed or prevented (US\$) | 190 | 261 | 461 |
| **Scenario B: dialysis for kidney failure** |  |  |  |
| Deaths prevented by preventing kidney failure | 70 | 51 | 27 |
| Years on dialysis avoided | 861 | 625 | 309 |
| Dialysis spending avoided (US\$ million) | 6.9 | 5.0 | 2.5 |
| Multiple of benchmark: diabetic kidney disease and AKI, health benefits only | 75× | 54× | 30× |
| Subtotal: patients without diabetic kidney disease, at half the benefit | 26× | 19× | 10× |
| Total including patients without diabetic kidney disease | 101× | 73× | 40× |
| Multiple including dialysis spending avoided, valued at the benchmark | 180× | 131× | 68× |
| Cost per death postponed or prevented (US\$) | 280 | 386 | 694 |

Multiples are of GiveWell’s benchmark of 0.00333 units of value per dollar; the funding threshold is 6. The count of people treated is not discounted.

## RESULTS

### Patients treated

In the base case, a nephrologist had 1,380 patients under care at any time and treated 4,692 people over a 25-year career, of whom 2,111 had diabetic kidney disease (Table 2). At any time, 342 additional patients with diabetic kidney disease were receiving sustained and appropriate treatment, as compared to the scenario where no funding was received. After accounting for loss to followup, this incremental benefit corresponds to 9,448 patient-years of added treatment over a nephrologist’s career.

### Health outcomes

In Step 1, treatment postponed 81 deaths, prevented 181 cases of kidney failure and prevented 103 cardiovascular events over a nephrologist’s career, whereas dialysis of people with AKI averted a further 84 deaths. In analyses that accounted for non-completion of training or failure to return home after completion of training, and that discounted future benefits (Step 3), the estimated benefits were 33 deaths postponed, 75 cases of kidney failure prevented, 42 cardiovascular events prevented and 34 AKI-related deaths averted.

In Scenario B, in which kidney failure is treated with dialysis, the 181 cases of kidney failure prevented in Step 1 corresponded to 70 deaths prevented, 861 years on dialysis avoided and US$6.9 million in dialysis spending avoided. Corresponding benefits were 27 deaths, 309 years and US$2.5 million in Step 3.

### Cost-effectiveness

At Step 3, the benefit of chronic care for diabetic kidney disease and dialysis for AKI together was 41 times GiveWell’s benchmark in Scenario A and 30 times the benchmark in Scenario B, as compared to the funding threshold of six (Table 2); the cost per death postponed or prevented was US$461 and US$694, respectively (US$261 and US$386 before discounting). The benefits of dialysis for AKI alone were 14 times the benchmark, and those attributable to care of people with chronic kidney disease were 8 times the benchmark when only the direct effect of treatment on death was counted and kidney failure was ignored. In Scenario A, deaths postponed by the direct effect of treatment and deaths prevented by preventing kidney failure were counted separately, although some patients could be counted through both routes; when deaths prevented by preventing kidney failure were excluded entirely, the benefit was 22 times the benchmark.

When benefits attributable to the treatment of patients without diabetic kidney disease were added, the totals were 57 and 40 times the benchmark in Scenarios A and B, respectively. When averted dialysis spending in Scenario B was valued at the benchmark rate as opposed to being assigned no value, the multiple for diabetic kidney disease and AKI increased from 30 to 68; each dollar of the grant led to US$38 of averted spending on dialysis care.

### Sensitivity analyses

Results varied with the proportion of patients on treatment and with the number of patients under care, but remained above the funding threshold across all ranges considered (Table 3). At Step 3, the multiple was 51 in Scenario A and 36 in Scenario B when 80% of patients under a nephrologist were receiving appropriate treatment, as compared to 31 and 24 when only 40% were receiving appropriate treatment. When the proportion of patients on treatment without a nephrologist was increased from 5% to 30%, the multiples were 28 and 23; when it was 60%, so that chronic care by a nephrologist added no benefit, the multiple was 14 in both scenarios.

**Table 3.** Sensitivity analyses: multiple of GiveWell’s benchmark for diabetic kidney disease and AKI together.

| **Analysis** | **Patients under care** | **Scenario A: Step 1 / 2 / 3** | **Scenario B: Step 1 / 2 / 3** |
|---|---|---|---|
| Base case (60% on treatment; 2 visits per patient/y) | 1,380 | 99 / 72 / 41 | 75 / 54 / 30 |
| 80% of patients under a nephrologist on treatment | 1,380 | 124 / 90 / 51 | 91 / 66 / 36 |
| 40% of patients under a nephrologist on treatment | 1,380 | 75 / 54 / 31 | 59 / 43 / 24 |
| 4 visits per patient/y | 690 | 66 / 48 / 27 | 54 / 39 / 22 |
| 22 clinic patients per week | 506 | 57 / 41 / 23 | 48 / 35 / 20 |
| 120 clinic patients per week | 2,760 | 165 / 120 / 68 | 117 / 85 / 47 |
| Multi-way sensitivity analysis that simultaneously sets three key parameters to their lowest plausible values: (22 clinic patients per week; 40% on treatment; lower estimate of benefit of dialysis for AKI) | 506 | 30 / 22 / 12 | 24 / 18 / 10 |

When all newly treated patients were assumed to be already receiving blood pressure control and RAAS blockade, so that only the SGLT2 inhibitor was added, the multiples were 29 and 22. When the effects of chronic care and of dialysis for AKI were reduced together, the multiple remained above the funding threshold across all plausible scenarios. For example, value for money remained above the threshold provided that the nephrologist provided acute dialysis for at least 6 additional adults annually (as compared to the base case of 13.5), or whenever the benefit of chronic care was at least 22% (Scenario A) or 36% (Scenario B) of its base-case value (Supplementary Figure 1).

When each patient was assumed to be seen four times annually instead of twice, the nephrologist had 690 patients under care and the multiples were 27 and 22. When the number of clinic patients per week was varied from 22 to 120, the multiples ranged from 23 to 68 in Scenario A and from 20 to 47 in Scenario B. When three influential inputs were set to their least favorable values simultaneously, the multiples were 12 and 10. When 22 inputs were varied one at a time, the multiple at Step 3 ranged from 23 to 68 in Scenario A and from 20 to 47 in Scenario B, and remained above the funding threshold in every analysis (Figure 2); the most influential inputs were the number of clinic patients per week, the proportion of patients on treatment, and the number of adults dialyzed for AKI and their mortality.

Results were similar in the probabilistic sensitivity analysis. Specifically, the median benefit was 37 times the benchmark (95% uncertainty interval 20 to 64) in Scenario A and 28 (16 to 48) in Scenario B, and exceeded the funding threshold in more than 99.9% of iterations in both scenarios.

### Benefits not included in the main results

As expected, each of the illustrative analyses increased the estimated benefit of funding (Table 4).

**Table 4.** Benefits not included in the main results: illustrative analyses (multiple of GiveWell’s benchmark at Step 3)

| **What is changed** | **Counted now** | **Illustrative value** | **Scenario A** | **Scenario A, all patients** | **Scenario B** | **Scenario B, all patients** |
|---|---|---|---|---|---|---|
| Base case |  |  | 41 | 57 | 30 | 40 |
| **Benefits not counted** |  |  |  |  |  |  |
| Years of treatment counted after patients leave the clinic | 5 | 10 | 42 | 59 | 31 | 42 |
| Share of those patients who continue treatment | 56% | 80% | 41 | 58 | 31 | 41 |
| Their annual risks relative to patients under care | 0.5 | 1.0 | 42 | 59 | 31 | 42 |
| Adults dialyzed for AKI/y | 15 | 30 | 54 | 71 | 44 | 54 |
| Other inpatients whose death is prevented/y | 0 | 3 | 53 | 69 | 42 | 53 |
| Children with AKI whose death is prevented/y | 0 | 1 | 47 | 64 | 36 | 47 |
| Further patients managed by supervised staff, as a share of the nephrologist’s own | 0 | 10% | 43 | 62 | 32 | 43 |
| Additional nephrologists trained locally per returned fellow | 0 | 1 | 68 | 96 | 51 | 68 |
| **Inputs that could take more favorable values** |  |  |  |  |  |  |
| Share of fellows who complete training | 79.8% | 95% | 48 | 68 | 36 | 48 |
| Value of a death prevented in CKD (units) | 55 | 65 | 46 | 65 | 33 | 45 |
| Years of practice | 25 | 30 | 45 | 63 | 33 | 45 |
| Benefit to patients without diabetic kidney disease, relative to those with it | 0.5 | 1.0 | 41 | 74 | 30 | 51 |

Each row changes one input and leaves all others at their base-case values. “All patients” adds patients without diabetic kidney disease at half the benefit (or at the value shown in the last row). The row for children uses GiveWell’s value of 134 units for a death at ages 5 to 9; the row for training assumes that the locally trained nephrologist begins practice 10 years after the returned fellow.

### Results in conventional units

From the perspective of the funder, the cost per DALY averted was US$37 in Scenario A and US$47 in Scenario B (Table 5). From the perspective of the health system, the cost per DALY averted was US$722 in Scenario A (range US$410 to US$1,369 when unit costs were varied one at a time). At a discount rate of 3% per year, the corresponding values were US$29, US$37 and US$656. In the probabilistic analysis, the health system cost per DALY averted in Scenario A was below US$1,078 (the lowest gross domestic product per person among the four countries) in 85% of iterations, and funding the fellowship was cost-saving in Scenario B in 84% of iterations.

**Table 5.** Results in conventional units for one fellowship funded, by perspective.

| **Outcome** | **Scenario A: no dialysis for kidney failure** | **Scenario B: dialysis for kidney failure** |
|---|---|---|
| **Health outcomes** |  |  |
| Deaths averted | 142 | 95 |
| Life-years gained, undiscounted | 4,680 | 3,465 |
| Life-years gained | 1,795 | 1,265 |
| DALYs averted | 1,795 | 1,409 |
| **Funder perspective** |  |  |
| Cost of the fellowship (US\$) | 65,694 | 65,694 |
| Cost per death averted (US\$) | 461 | 694 |
| Cost per life-year gained (US\$) | 37 | 52 |
| Cost per DALY averted (US\$) | 37 | 47 |
| **Health system perspective** |  |  |
| Cost of the fellowship, whoever pays (US\$) | 65,694 | 65,694 |
| Medicines and monitoring for additional patients on treatment (US\$) | 699,618 | 699,618 |
| Salary of the nephrologist (US\$) | 267,407 | 267,407 |
| Dialysis for AKI (US\$) | 263,808 | 263,808 |
| Spending on dialysis for kidney failure avoided (US\$) | 0 | -2,472,675 |
| Total cost (US\$) | 1,296,527 | -1,176,148 |
| Cost per death averted (US\$) | 9,105 | Cost-saving |
| Cost per life-year gained (US\$) | 722 | Cost-saving |
| Cost per DALY averted (US\$) | 722 | Cost-saving |
| **Health system perspective: cost per DALY averted (US\$) when one input is varied** |  |  |
| Medicines and monitoring, US\$36 per patient/y | 410 | Cost-saving |
| Medicines and monitoring, US\$479 per patient/y | 1,369 | Cost-saving |
| Salary of the nephrologist, US\$2,900/y | 590 | Cost-saving |
| Salary of the nephrologist, US\$53,500/y | 880 | Cost-saving |
| Dialysis for AKI, US\$1,040 per course | 656 | Cost-saving |
| Dialysis for AKI, US\$3,550 per course | 850 | Cost-saving |
| Dialysis for kidney failure, US\$2,900 per patient/y | 722 | 284 |
| Dialysis for kidney failure, US\$27,400 per patient/y | 722 | Cost-saving |
| Years of life per death averted, shorter values (10 in CKD; 20 in AKI) | 965 | Cost-saving |
| Years of life per death averted from life tables (21 in CKD; 34 in AKI) | 603 | Cost-saving |
| Discount rate of 3%/y for costs and effects | 656 | Cost-saving |

All values are for one fellowship funded, after allowance for fellows who do not complete training or do not return home, and after discounting at 4% per year unless stated. Life-years gained assume 15 years per death averted in CKD and 30 years per death averted in AKI. DALYs averted are life-years gained plus, in Scenario B, years lived with disability on dialysis that were avoided. From the perspective of the health system, the total cost includes the cost of the fellowship. Costs are incremental to those incurred without the additional nephrologist; in Scenario B, the spending on dialysis avoided corresponds to 309 patient-years of dialysis at US\$8,000 per year, after discounting. The unit costs for medicines and monitoring and for the salary of the nephrologist are itemized in Supplementary Tables 1 and 2. DALY, disability-adjusted life-year.

After adjustment to 2024 dollars, this exceeds the published opportunity-cost thresholds for Ethiopia, Tanzania and Uganda and lies within the published range for Kenya (approximately US$650 to US$856); it is lower than gross domestic product per person in each of the four countries. In Scenario B, the spending on dialysis for kidney failure that was avoided (US$2.5 million) exceeded all other costs (US$1.3 million), meaning that funding the fellowship was cost-saving; this remained the case provided that dialysis cost more than US$4,195 per patient per year. When only some patients with kidney failure would otherwise have received dialysis, results fell between those for the two scenarios: the cost per DALY averted from the perspective of the health system was US$399 when this proportion was 25%, and funding the fellowship was cost-saving when it exceeded 52%. When shorter gains in survival were assumed (10 and 20 years), the cost per DALY averted was US$49 and US$60 from the perspective of the funder, and US$965 from the perspective of the health system in Scenario A.

## DISCUSSION

In this decision-analysis modeling study of fellowships to train nephrologists for Kenya, Uganda, Ethiopia and Tanzania, we estimated the projected health and economic benefits of funding one additional fellowship, and compared them to the benchmark set by a major philanthropic funder. We found that the anticipated benefits were substantial: 41 times greater than GiveWell’s benchmark when kidney failure was assumed to be untreated and 30 times greater than the benchmark when kidney failure was assumed to be treated with chronic dialysis, as compared to the funder’s typical criterion of six for an attractive intervention. Although clinical benefits were smaller when chronic dialysis was assumed to be available, this was offset by a much larger economic benefit due to the averted costs of chronic dialysis. Since chronic dialysis is available to only some patients with kidney failure in these countries, the true result lies between these two scenarios.

When expressed in conventional units, funding one fellowship averted an estimated 1,795 DALYs at a cost to the funder of US$37 per DALY averted when kidney failure was assumed to be untreated, and 1,409 DALYs at US$47 per DALY averted when kidney failure was assumed to be treated with chronic dialysis (Table 5). From the perspective of the health system, the cost per DALY averted when kidney failure was assumed to be untreated (US$722) exceeded published opportunity-cost thresholds for three of the four countries; medicines and monitoring accounted for 54% of this cost.

Results were consistent when we added benefits due to treatment of dialysis for AKI; after allowing for fellows who do not complete training or do not return home; after accounting for discounting; and across all sensitivity analyses. These findings are important because the shortage of nephrologists in sub-Saharan Africa is well-described [9,10], whereas the health benefit that would result from addressing it has not previously been expressed in units that allow comparison with other potential interventions.

Why is the estimated benefit so large? First, the cost of a fellowship is low in relation to the large number of patients that are subsequently seen: an up-front expenditure of US$65,694 will allow ∼25 years of subsequent independent practice, during which the typical nephrologist in one of the target countries has nearly 1400 patients under care at any time. Second, since contemporary treatments for the prevention and management of chronic kidney disease are effective [2–5], and because few patients receive sustained treatment where there is no nephrologist, each additional nephrologist leads to a substantial reduction in adverse outcomes among patients who are at high risk. Third, dialysis for severe AKI prevents death in young adults (mean age 37 years in one recent series [28]), to whom GiveWell’s framework assigns a relatively high value. Indeed, the benefit of providing dialysis for AKI alone was 14 times the benchmark, further underscoring the conclusion that funding additional training for nephrologists in this setting is likely to be very economically efficient.

We did not identify any prior evaluation of the costs and consequences of funding training programs for nephrologists. Available studies in LMIC focus on the economic and clinical consequences of the treatments that nephrologists deliver, which as expected are highly cost-efficient. In Ethiopia, treatment of hypertension cost US$1,125 per disability-adjusted life-year averted overall and US$559 to US$905 among people with diabetes and CKD [33], while in Thailand, the addition of an SGLT2 inhibitor to standard care for CKD was cost-saving, largely because dialysis was avoided [34]; and emerging work from three major nephrology societies shows that funding of SGLT2i for people with CKD is cost saving in all plausible scenarios. Although our findings do not directly address the cost-effectiveness of these treatments per se, they do suggest that the workforce required to deliver them can be trained at a cost that is low in relation to the benefit.

Our findings were most sensitive to the number of patients that a nephrologist treats and to the size of the benefit that accrues to each patient. First, the benefit of dialysis for AKI is driven by a small number of patients (15 adults per nephrologist per year). Clinical experience suggests that nearly all patients with AKI who are deemed to require dialysis will die if they do not receive it, although recent data indicate that some such patients survive [6,31,32]. Therefore we assumed that 53% of untreated patients would die, attributed only 75% of the observed difference in mortality to dialysis, and tested alternative estimates in sensitivity analyses. The benefit remained at 33x and 23x the benchmark when the lowest published estimate of benefit was used. Since dialysis for AKI typically lasts only a few days [28] but typically cannot be provided without a nephrologist on site, this benefit depends directly on the workforce. Second, the benefit of treating CKD depends on the number of patients under care and on the effectiveness of treatment, which we took from randomized trials and varied across the reported confidence intervals. Third, the number of patients that would be seen each week likely varies across settings and between individuals, and could be lower if nephrologists spend more of their time providing dialysis. However, the projected benefit remained more than 3x the funding threshold even when only 22 patients per week were assumed to be seen. Fourth, the benefits remained above the threshold even when we simultaneously set three key parameters at their lowest plausible values; the projected benefit remained 1.6 to 2.1 times the funding threshold, and either chronic care or acute dialysis alone was sufficient to exceed the threshold (Supplementary Figure 1).

Our analysis has limitations that should be considered when interpreting results. First, there are no randomized trials that evaluate the outcomes following directly from nephrologist care. Second, we assumed that none of the modeled care would have been delivered in the absence of philanthropic funding. This assumption is plausible given that nephrologists in these countries are working at full capacity: even if 130 additional nephrologists were trained for these four countries, nephrologist density would increase by only 0.4 per million population, thus remaining below the median for Africa (1.1 per million population [9]) and <10% of the global median [36]). In addition, the number of training places limits the nephrology workforce in these countries, so each funded fellowship adds a nephrologist who would not otherwise have been trained. Third, the lack of trial data meant that some assumptions were necessary. Fourth, we did not compare nephrologist care with models in which nurses or primary care clinicians deliver treatment for CKD, which could achieve part of the benefit at lower cost. However, we estimated the potential effects of nephrologist care based on available data and a comprehensive literature review, and did a comprehensive range of sensitivity analyses. More importantly, in reality these allied health professionals would require training before they could be deployed, and nephrologists are best placed to deliver such training. Therefore, the benefits of care delivered by these other professionals is likely an additional benefit rather than an offset or alternative. The potential benefits of training additional nephrologists remained above the funding threshold in all scenarios, suggesting that our conclusions are robust.

Despite these limitations, our primary analyses omitted several benefits that are plausible but difficult to estimate (eg benefits for patients without diabetic kidney disease; costs and consequences of averted non-fatal cardiovascular events; or benefits due to treatment of children with AKI, patients managed by supervised staff, including allied health professionals as above, or the patients of nephrologists trained by returned fellows). Therefore, our quantitative estimates are more likely to underestimate the true benefits of nephrologist training (Table 4).

In conclusion, we found that funding fellowships to train nephrologists for four East African countries is likely to yield large health benefits. Results were robust to extensive sensitivity analyses and substantially exceeded the benchmark for funding set by a major philanthropic organization. These findings support the importance of initiatives to strengthen the nephrology workforce in LMIC generally and sub-Saharan Africa specifically – and argue in favor of urgent action on this issue by funders, consistent with the World Health Assembly resolution on kidney health [7].

## Data Availability

All data used in this study are from the published sources cited. The model workbook is available from the corresponding author on request.

## DECLARATION OF GENERATIVE AI AND AI-ASSISTED TECHNOLOGIES IN THE MANUSCRIPT PREPARATION PROCESS

During the preparation of this work, the authors used Claude (Anthropic) to construct the decision-analytic model, perform the analyses, identify and extract inputs from published sources, prepare the tables, write the code that generated the figures, and draft large sections of the text. The authors designed the study, decided the assumptions used and checked results after the analysis was complete, then comprehensively edited the text line by line. ChatGPT (OpenAI) was then used to check the calculations independently and to review the methods and results. After using these tools, the authors reviewed and edited the content as needed and take full responsibility for the content of the published article.

## SUPPLEMENTARY MATERIAL

**Supplementary Table 1.** Components of the cost of medicines and monitoring per patient per year (US$)

| **Component** | **Lowest** | **Base case** | **Highest** | **Unit prices and sources** |
|---|---|---|---|---|
| Generic SGLT2 inhibitor | 16 | 120 | 326 | Lowest: estimated cost-based price of dapagliflozin, US\$1.30 per month [37]. Base case: generic dapagliflozin, US\$10 per month (Tanzania, 2023; personal communication reported in [38]). Highest: empagliflozin 10 mg, TZS 2,322 per tablet [39]. |
| RAAS blocker (enalapril 10 mg daily) | 9 | 16 | 42 | Lowest, median and highest supplier prices per tablet: US\$0.0257, US\$0.0442 and US\$0.1159 [40]. |
| Amlodipine 5 mg daily | 3 | 6 | 24 | Lowest, median and highest supplier prices per tablet: US\$0.0070, US\$0.0158 and US\$0.0662 [40]. |
| Laboratory tests, twice per year | 6 | 32 | 67 | Lowest: creatinine and urinalysis (TZS 6,000 and TZS 1,700) [39]. Base case: also potassium and HbA1c (TZS 6,000 and TZS 28,000) [39]. Highest: median prices of creatinine, electrolytes, HbA1c and urine albumin in private hospitals in Uganda (US\$3.1, US\$6.9, US\$11.1 and US\$12.5) [41]. |
| Clinic visits, twice per year | 2 | 5 | 19 | Consultation fee per visit: clinical officer TZS 3,000, general practitioner TZS 7,000 [39]; specialist TZS 25,000 (newspaper report). |
| **Total** | **36** | **179** | **479** | **The model uses US\$180 in the base case.** |

Annual cost per patient. Tanzanian shillings (TZS) were converted at TZS 2,598 per US\$ (World Bank, 2024 average). Prices from the international price guide [40] are 2015 supplier prices and exclude freight and local mark-ups. RAAS, renin-angiotensin-aldosterone system; SGLT2, sodium-glucose cotransporter-2.

**Supplementary Table 2.** Salary of a nephrologist per year in the four countries.

| **Country** | **Salary per year (US\$)** | **Post and basis** | **Source** |
|---|---|---|---|
| Kenya | 39,300 | Midpoint of the top of the scale for a chief medical specialist (KES 576,120 per month; US\$53,500 per year) and a reported salary for a medical officer (US\$2,100 per month; US\$25,200 per year) | [45] |
| Uganda | 40,100 | Consultant, UGX 12.3 million per month, financial year 2022/23 | [44] |
| Ethiopia | 2,900 | Senior specialist with subspecialty training, ETB 20,000 per month before tax | [45] |
| Tanzania | 23,400 | Nephrologist at a national hospital, US\$1,951 per month (employer cost; the source does not state whether this is for a full-time post) | [43] |
| **Mean** | **26,400** | **The model uses US\$26,000 in the base case; the lowest and highest values above (US\$2,900 and US\$53,500) were used in sensitivity analyses.** |  |

Local currencies were converted at World Bank annual average exchange rates: KES 129.3 per US\$ (2025), UGX 3,690 per US\$ (2022) and ETB 82.6 per US\$ (2024).

**Supplementary Figure 1.**
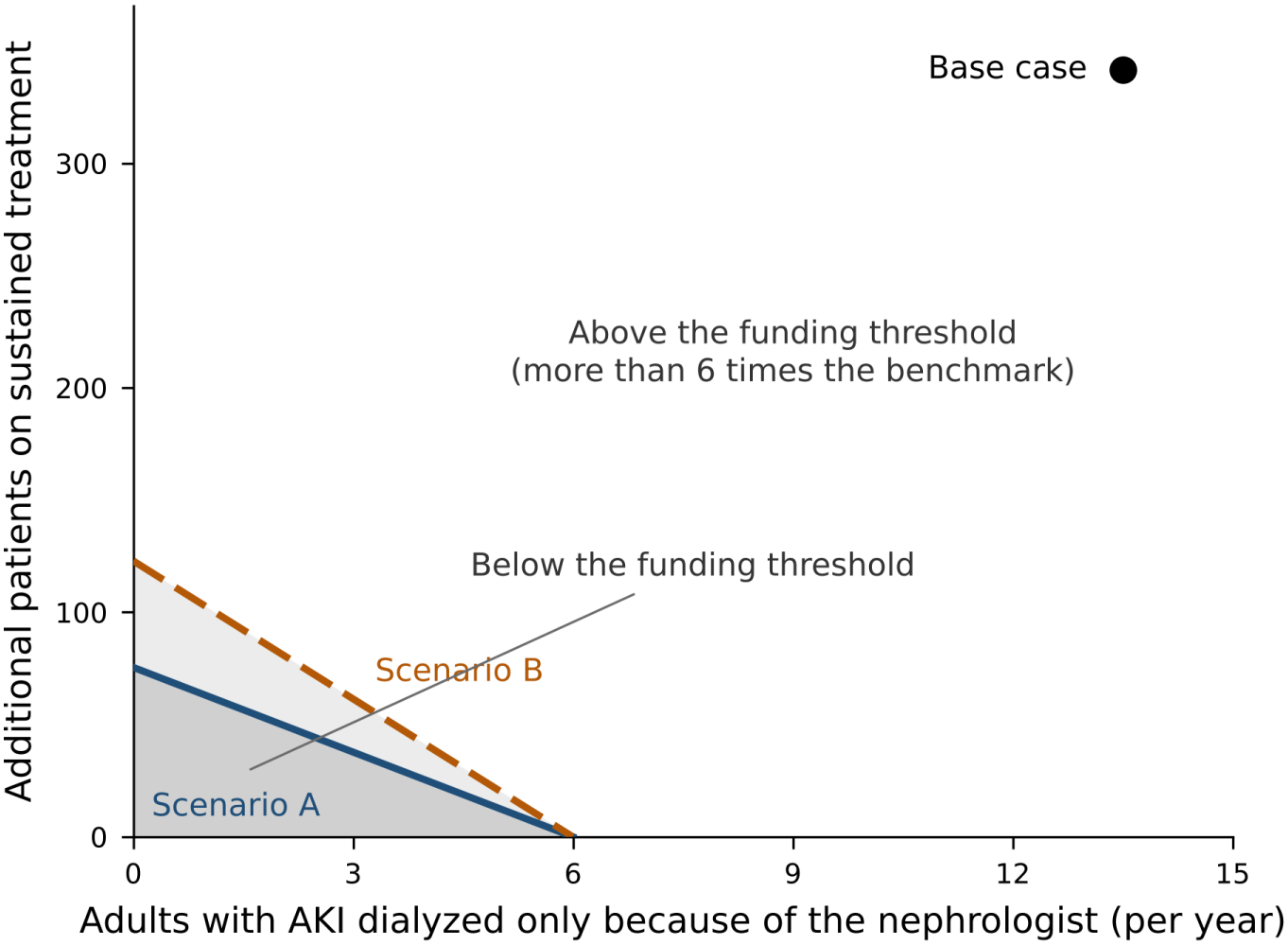
Combinations of the effects of chronic care and of dialysis for AKI at which the benefit equals the funding threshold. Benefit in the model can accrue from both chronic care and acute dialysis. The solid and dotted lines demonstrate the combinations of benefit from these two sources at which the benefit at Step 3 equals six times GiveWell’s benchmark (the funding threshold). Results are presented separately for Scenario A (no dialysis for kidney failure) and Scenario B (dialysis for kidney failure). All other inputs were held at their base-case values. Combinations above and to the right of a line exceed the threshold in that scenario. The black dot shows the base case (13.5 adults with AKI per year and 342 additional patients with diabetic kidney disease on sustained treatment). AKI, acute kidney injury.

## METHODS APPENDIX

### Design and perspective

We did a decision-analysis modeling study to estimate the health benefit that results from funding one two-year nephrology fellowship for a physician from Kenya, Uganda, Ethiopia or Tanzania. We expressed that benefit in the units of value used by GiveWell (a major philanthropic funder) so that it could be compared with the threshold that GiveWell applies when evaluating grant applications [12–14]. GiveWell expresses all benefits on a common scale, on which preventing the death of a 40-year-old is assigned 86 units and avoiding one year of disability 2.3 units [13].

The analysis took the perspective of a philanthropic funder. The cost of funding comprised the cost of the fellowship as funded by the grant. The costs of medicines, laboratory testing, dialysis and the salaries of former fellows after the completion of training (which are borne by governments, insurers and families) were excluded.

### Structure of the model

Because of the severe workforce shortage in the target countries, we assumed that each trained nephrologist would treat patients who would otherwise go untreated. The model was based on the projected clinical output for one nephrologist in one year of practice and then multiplied by the number of years of practice (Figure 1). We considered the two activities for which the evidence of benefit is strongest: sustained medical treatment of people with CKD who attend the nephrologist’s clinic, and dialysis for adults with severe AKI.

### Patients under care

We based the number of clinic patients on reports from colleagues in Ghana, Kenya, Tanzania, Uganda and Nigeria. In the base case, we used 60 patients per week per nephrologist. In addition to their outpatient duties, these nephrologists typically provide dialysis and inpatient care. Assuming 46 clinic weeks per year and an average of two visits per patient per year, each nephrologist would have 1,380 patients under care at any time. Since some patients could be seen more frequently, we did a sensitivity analysis assuming that patients were seen four times each year (690 patients under care). We assumed that 10% of patients would leave care each year because of death, kidney failure, outmigration or loss to follow-up, and that they would be replaced by an equal number of new patients (138 per year), so that the number of patients under care remained constant.

### Sustained treatment of diabetic kidney disease

In the primary analysis, we assessed benefit only for patients with diabetic kidney disease, who were assumed to account for 45% of the nephrologist’s patients [15–17]. In this analysis, patients with all other forms of kidney disease were considered not to benefit from nephrology care. Appropriate treatment was defined as the combination of blood pressure control, blockade of the renin-angiotensin-aldosterone system (RAAS) and a sodium-glucose cotransporter-2 (SGLT2) inhibitor. We assumed that 60% of patients with diabetic kidney disease under the care of a nephrologist would receive sustained appropriate treatment, as compared to 5% in the absence of nephrologist care. This proportion was varied to 80% and 40% in sensitivity analyses.

In the absence of treatment, we assumed annual risks of 4.0% for death from any cause [16]; 3.95% for kidney failure [15,18]; and 4.2% for myocardial infarction, stroke or cardiovascular death [19]. Treatment effects were taken from randomized trials and meta-analyses of trials (Table 1). The combined relative risk was 0.77 for death from any cause (0.86 for blood pressure control [2], 1.00 for RAAS blockade [3] and 0.90 for an SGLT2 inhibitor [5]) and 0.49 for kidney failure (0.72 for RAAS blockade [3] and 0.68 for an SGLT2 inhibitor added to RAAS blockade [4]). We counted cardiovascular events prevented (combined relative risk 0.73) [4,20] but did not assign them any value; we took this conservative approach to avoid double-counting of cardiovascular deaths.

### Kidney failure

Since access to dialysis for kidney failure varies between and within the four target countries (and will increase over time), we modeled two scenarios that represent the extremes of the range, assuming that the truth lies between the two. We also calculated results for intermediate levels of access to dialysis. In Scenario A, no patient with kidney failure receives dialysis, so that every kidney failure prevented is a death prevented and no cost is incurred. In Scenario B, every patient with kidney failure receives dialysis; half die within four years (as compared to 12% of treated patients without kidney failure) and dialysis costs US$8,000 per patient per year [21–23]. We counted time on dialysis for 10 years after kidney failure (an expected 4.75 years per patient) and valued it using the difference between the disability weights for kidney failure treated with dialysis (0.571) and stage 4 CKD (0.104) [24]. We reported the averted costs of dialysis treatment in dollars and excluded them from the main estimates for Scenario B.

### Patients who are lost to follow-up

Because a patient who has been started on effective treatment continues to benefit whether or not they return to the clinic, we assumed that benefits would continue for patients who left care for reasons other than death or kidney failure (3.8% of patients per year). We assumed that 56% of these patients would continue treatment [25], that they would do so for five years, and that their annual risks would be half those of patients who remained under care, on the assumption that patients who are lost to follow-up tend to have milder disease [26]. We did not ascribe any benefit after five years.

### Patients without diabetic kidney disease

Although the relative effects of SGLT2 inhibitors are similar in people with and without diabetes [5,27], in the main analysis we assumed that the 55% of patients without diabetes would receive no benefit. In a sensitivity analysis, we assumed that these patients would derive half the clinical benefit of appropriate treatment, compared to patients with diabetic kidney disease, and included these benefits in the results.

### Acute kidney injury

We assumed that each nephrologist would provide acute dialysis for 15 adults with AKI per year, of whom 90% would not otherwise have received dialysis [28–30]. We assumed that mortality would be taken as 53% when dialysis was needed and not received and 20% when it was received (45 of 85 and 12 of 61 patients, respectively) [31]. Because the source data used to model this treatment effect were from a cohort that was not randomized and that included patients with both acute and chronic kidney failure, we assumed that only 75% of the apparent benefit was due to dialysis. This estimate is compatible with estimates from prior literature [32], including a systematic review of studies in sub-Saharan Africa [6]. We did not include any benefit associated with treatment of children with AKI, nor the benefit of treating AKI in adults that did not require dialysis. We did not include the costs or consequences of chronic dialysis for patients whose kidney function did not recover.

### Valuation, cost and reductions applied

We used GiveWell’s approach to valuation of clinical benefits. The median age of patients in whom CKD-related deaths were prevented was assumed to be 55y [16], corresponding to 55 units, and the median age of those in whom AKI-related deaths were prevented was assumed to be 40y (86 units). Each year lived with disability that was averted was valued at 2.3 units [13]. The cost of one fellowship was US$52,800 (a stipend of US$24,000 per year for two years plus 10% for administration); after the addition of a proportionate share of program costs (accreditation, evaluation and management), the cost per fellow funded was assumed to be US$65,694. We expressed cost-effectiveness as a multiple of GiveWell’s benchmark of 0.00333 units of value per dollar (one unit per US$300), which is the value in GiveWell’s calculation sheet [49]; GiveWell’s funding threshold at present is six times this benchmark [12,14]. GiveWell’s public summary rounds the benchmark to approximately 0.003 [12]; with that value, the corresponding results at Step 3 would be 45 and 34 times the benchmark in Scenarios A and B, respectively.

We report results in three steps so that the effect of each reduction is visible. Step 1 assumed that the fellow completes training, returns home and practices for 25 years. Step 2 also modeled the impact of funding some fellows who do not complete training (79.8% completion, based on 530 end-of-training reports from 664 fellowships) or who do not return home to practice after successful completion of a fellowship (91% return) [11]. Step 3 included the same assumptions as Step 2, but also discounted future benefits at 4% per year, with practice beginning an average of 3.5 years after the start of the grant. In Scenario B, Step 3 also discounted years on dialysis and deaths on dialysis over the years after kidney failure in which they would have occurred (an expected 4.14 discounted years on dialysis per patient).

### Sensitivity analyses and benefits not included

In sensitivity analysis, we varied one input at a time: the proportion of patients on sustained treatment under a nephrologist (80% and 40%), the number of visits per patient per year (four), and the number of clinic patients per nephrologist per week (22, the midpoint of the range of 15 to 30 reported by a colleague in Nigeria, and 120, the highest value reported by colleagues). Because nurses or primary care clinicians could deliver part of this treatment, we also increased the proportion of patients on treatment without a nephrologist from 5% to 30% and to 60% (at which chronic care by a nephrologist adds no benefit). In a further analysis, all newly treated patients were assumed to be already receiving blood pressure control and RAAS blockade, so that only the SGLT2 inhibitor was added. We also reduced the effects of chronic care and of dialysis for AKI together, to identify the combinations at which the multiple fell below the funding threshold (Supplementary Figure 1). We also varied 22 inputs one at a time across ranges that were taken from published confidence intervals or alternative published estimates where these were available, and from stated assumptions otherwise, and displayed the results as a tornado plot (Figure 2). Finally, we set three influential inputs to their least favorable values simultaneously (22 clinic patients per week, 40% of patients on treatment, and the lower published estimate of the benefit of dialysis for AKI). In addition, since the main analysis omits several benefits that are plausible but difficult to quantify, we estimated the potential size of each using illustrative values: longer or more complete continuation of treatment after patients leave the clinic; a larger number of adults with AKI, the inclusion of benefits from the treatment of inpatients without severe AKI but with other kidney-related problems such as electrolyte abnormalities; additional patients managed by other health professionals whom the nephrologist supervises; and additional patients managed by other nephrologists who were subsequently trained by the returned fellow.

We also examined four inputs that could reasonably take more favorable values (completion of training, the value assigned to a death in CKD, the length of each nephrologist’s career, and the benefit assigned to patients without diabetic kidney disease). These illustrative analyses were excluded from the main results.

Probabilistic sensitivity analysis. We varied 25 inputs simultaneously over 10,000 iterations. Relative risks were drawn from lognormal distributions defined by their published 95% confidence intervals. The proportion of patients who continue treatment after leaving the clinic was drawn from a beta distribution defined by its published confidence interval [25]. Mortality in AKI without and with dialysis was drawn from beta distributions based on the counts in the base-case cohort (45 of 85 and 12 of 61 patients, respectively) [31]. All other inputs were drawn from PERT distributions bounded by the ranges used in the one-way analyses, with the base-case value as the most likely value; the years of life gained in CKD and in AKI were taken from a single shared draw. The discount rate, the values assigned to deaths, the cost of the fellowship and the structural assumptions were held fixed, and inputs were assumed to be independent. We report the median and the 2.5th and 97.5th percentiles (95% uncertainty interval). Since most of the ranges are assumptions, these intervals and probabilities should be read as conditional on those ranges and on the structure of the model.

### Results in conventional units

To allow comparison with other economic evaluations, we also expressed results in conventional units: deaths averted, life-years gained and disability-adjusted life-years (DALYs) averted. We assumed that each death averted in a patient with CKD led to 15 additional years of life and that each death averted in an adult with AKI led to 30 additional years of life, and discounted these years at 4% per year; these values are lower than the life expectancy at the corresponding ages in the four countries (approximately 21 and 34 years, respectively [46]). The value for CKD is consistent with the annual risks used in the model, which imply a remaining life expectancy in Scenario A of approximately 12 years without treatment and 20 years with sustained treatment.

In sensitivity analyses, we used these life-table values and also shorter values of 10 and 20 years. We considered two perspectives. The perspective of the funder included only the cost of the fellowship. The perspective of the health system also included the cost of medicines and monitoring for the additional patients who receive sustained treatment (US$180 per patient per year, comprising a generic SGLT2 inhibitor, a generic RAAS blocker, amlodipine, and laboratory testing and clinic visits twice per year [37–42]; Supplementary Table 1), the salary of the nephrologist (US$26,000 per year, the mean of estimates for the four countries [43–45]; Supplementary Table 2), the cost of dialysis for AKI (US$1,900 per course [35]) and, in Scenario B, the reduction in spending on dialysis resulting from averted kidney failure. All costs are incremental to those incurred without the additional nephrologist that results from funding the training program. We varied each unit cost across the range of published values (Table 5).

We compared results with published opportunity-cost thresholds for the four countries (US$117 to US$647 per DALY averted in 2015 US dollars [47]; approximately US$155 to US$856 after adjustment to 2024 dollars using the US consumer price index [50]) and with gross domestic product per person (US$1,078 to US$2,133 in 2024 [48]).

## REFERENCES

1. GBD Chronic Kidney Disease Collaboration. Lancet 2020;395:709. PMID 32061315.

2. Malhotra R, et al. JAMA Intern Med 2017;177:1498. doi:10.1001/jamainternmed.2017.4377

3. Brenner BM et al. N Engl J Med 2001;345:861. doi:10.1056/NEJMoa011161

4. Perkovic V et al. N Engl J Med 2019;380:2295. doi:10.1056/NEJMoa1811744

5. Nuffield Department of Population Health Renal Studies Group; SGLT2 inhibitor Meta-Analysis Cardio-Renal Trialists’ Consortium. Lancet 2022;400:1788. doi:10.1016/S0140-6736(22)02074-8

6. Olowu WA, et al. Lancet Glob Health 2016;4:e242. doi:10.1016/S2214-109X(15)00322-8

7. World Health Assembly. Resolution WHA78.6. 27 May 2025.

8. Kaze AD, et al. BMC Nephrol 2018;19:125. PMID 29859046.

9. Tannor EK, et al. Kidney Int Suppl 2024;13:12. doi:10.1016/j.kisu.2024.01.002

10. Swanepoel CR, et al. Kidney Int Suppl 2020;10:e49. doi:10.1016/j.kisu.2019.11.007

11. Harris DCH, et al. Kidney Int Suppl 2012;2:275. doi:10.1038/kisup.2012.32

12. GiveWell. Cost-effectiveness (web page). Accessed 4 December 2026.

13. GiveWell. Moral weights. https://www.givewell.org/how-we-work/our-criteria/cost-effectiveness/moral-weights. Accessed 5 December 2026.

14. GiveWell. Further scaling our malaria grantmaking. 26 October 2026. https://blog.givewell.org/2026/10/26/further-scaling-our-malaria-grantmaking/

15. Berhe, et al. Biomed Hub 2026;11:108. PMID 42433603.

16. Katatwire DD, Meremo A. BMJ Open 2025;15:e094121. doi:10.1136/bmjopen-2024-094121

17. Halle, et al. BMC Nephrol 2020. doi:10.1186/s12882-020-01760-6

18. Brennan AT, et al. BMJ Public Health 2024;2:e000799. doi:10.1136/bmjph-2023-000799

19. Neuen BL, et al. Circulation 2024;149:450. doi:10.1161/CIRCULATIONAHA.123.067584

20. Blood Pressure Lowering Treatment Trialists’ Collaboration. Lancet 2021;397:1625. PMID 33933205.

21. Baye TA et al. Cost Eff Resour Alloc 2024;22:25. doi:10.1186/s12962-024-00530-7

22. Memirie ST, et al. BMJ Glob Health 2025;10:e019074. doi:10.1136/bmjgh-2025-019074

23. Social Health Authority (Kenya). Facility payment report, July 2025 to April 2026.

24. Salomon JA, et al. Lancet Glob Health 2015;3:e712. PMID 26475018.

25. Aminde LN et al. J Am Heart Assoc 2025;14:e037555. doi:10.1161/JAHA.124.037555

26. Kalyesubula R, et al. BMJ Open 2022;12:e051267. PMID 35473721.

27. Wheeler DC, et al. Lancet Diabetes Endocrinol 2021;9:22. doi:10.1016/S2213-8587(20)30369-7

28. Ibrahim, et al. BMC Nephrol 2016;17:91. doi:10.1186/s12882-016-0313-8

29. Kilonzo, et al. Perit Dial Int 2012;32:261. doi:10.3747/pdi.2012.00083

30. Demba, et al. Afr Health Sci 2025;25:395. doi:10.4314/ahs.v25i1.30

31. Sylvanus E, et al. BMC Emerg Med 2019;19:11. doi:10.1186/s12873-019-0229-2

32. Macedo E, et al. PLoS Med 2021;18:e1003408. doi:10.1371/journal.pmed.1003408

33. Davari M, et al. PLoS One 2022. doi:10.1371/journal.pone.0273439

34. Vareesangthip K, et al. Adv Ther 2022. doi:10.1007/s12325-021-02037-6

35. Nemzoff C et al. Cost Eff Resour Alloc 2024. doi:10.1186/s12962-024-00545-0

36. A global assessment of kidney care workforce. Nephrol Dial Transplant 2024. PMID 39235198.

37. Barber MJ et al. JAMA Netw Open 2024. https://pmc.ncbi.nlm.nih.gov/articles/PMC10973901

38. Luyckx VA, Anandh U. Kidney Int Rep 2024. https://pmc.ncbi.nlm.nih.gov/articles/PMC10927974

39. National Health Insurance Fund (Tanzania). Price schedule, July 2024.

40. Management Sciences for Health. International Medical Products Price Guide, 2015 edition.

41. Kibirige D et al. Int J Equity Health 2017. https://pmc.ncbi.nlm.nih.gov/articles/PMC5571570

42. Republic of Kenya. Social Health Authority tariffs, Legal Notice 56 of 2025.

43. Mushi L et al. Health Econ Rev 2015. https://pmc.ncbi.nlm.nih.gov/articles/PMC4604162

44. Ministry of Public Service (Uganda). Salary structure for financial year 2022/23, as reported by the Daily Monitor.

45. Salary sources for Kenya and Ethiopia: BMC Health Serv Res 2023 (doi:10.1186/s12913-023-09928-0); Salaries and Remuneration Commission (Kenya) proposal, 2017; Addis Standard, 2025.

46. World Health Organization. Global Health Observatory life tables, 2023.

47. Ochalek J et al. BMJ Glob Health 2018. https://pmc.ncbi.nlm.nih.gov/articles/PMC6231096

48. World Bank. GDP per capita (current US$), 2024.

49. GiveWell. Cost-effectiveness benchmark calculation sheet. https://docs.google.com/spreadsheets/d/1o0l0xucYBa8rjVKwDHh_K5PZTN6GeoenaKz77bTMXa4/edit?gid=1110574950. Accessed 8 December 2026.

50. US Bureau of Labor Statistics. Consumer Price Index for All Urban Consumers, annual averages for 2015 and 2024.

51. Wilkinson T, et al. Value Health 2016;19:921. doi:10.1016/j.jval.2016.04.015

52. Husereau D, et al. BMJ 2022;376:e067975. doi:10.1136/bmj-2021-067975

